# Peanut Consumption, Circulating Metabolites, and Coronary Heart Disease: A Two-stage Prospective Metabolomic Study among Multi-ethnic Populations

**DOI:** 10.64898/2026.12.07.26369883

**Authors:** Lei Wang, Yanbo Zhang, Qibin Qi, Xiao-Ou Shu, Robert Kaplan, Bing Yu, Martha Daviglus, Bharat Thyagarajan, Hui Cai, Qiuyin Cai, Loren Lipworth, Deepak K. Gupta, Wei Zheng, Samara Sterling, Danxia Yu

## Abstract

**Aims:** To identify and validate circulating metabolites associated with peanut intake and coronary heart disease (CHD).

**Methods:** Discovery included 1,740 participants from a nested case-control study of incident CHD within the Southern Community Cohort Study (SCCS), Shanghai Women’s Health Study (SWHS), and Shanghai Men’s Health Study (SMHS); validation was conducted in the Prostate, Lung, Colorectal, and Ovarian Cancer Screening Trial (PLCO; N=2,315) and Hispanic Community Health Study/Study of Latinos (HCHS/SOL; N=5,164). Baseline peanut intake was estimated using food frequency questionnaires or dietary recalls, and circulating metabolites were profiled using untargeted metabolomics. Covariate-adjusted linear and conditional logistic regression assessed peanut-metabolite and metabolite-CHD associations, respectively. Significant findings (FDR <0.1) underwent validation in external cohorts. Peanut metabolite signatures (MetSigs) were constructed by summing validated metabolites weighted by ridge regression coefficients.

**Results:** Discovery identified 92 peanut-related metabolites, including 24 associated with CHD risk (FDR <0.1). Of these, 38 were replicated with peanut intake, mainly lipids (e.g., sphingolipids); seven were further replicated for associations with CHD incidence/mortality, including S-carboxyethylcysteine, N-acetylphenylalanine, sphingomyelin (d18:1/24:1, d18:2/24:0), gamma-glutamylvaline (pooled standardized ORs: 1.15-1.25), and three unnamed metabolites (ORs: 0.76-0.83). The SCCS-derived MetSig was associated with 16% lower CHD risk in SCCS (standardized OR [95%CI]: 0.84 [0.73, 0.97]) and 23% lower CHD mortality in PLCO (0.77 [0.63, 0.94]); the SWHS/SMHS-derived MetSig showed inverse but nonsignificant associations with CHD outcomes in SWHS/SMHS, PLCO, and HCHS/SOL.

**Conclusions:** Peanut intake was associated with a reproducible circulating metabolite profile linked to lower CHD risk. Further research should clarify causal pathways and population differences.

**Lay Summary:** In this study of nearly 10,000 adults from racially, ethnically, and geographically diverse backgrounds, peanut consumption was linked to a reproducible circulating metabolite profile associated with lower CHD risk, providing mechanistic insights into the potential mechanisms underlying its cardiovascular benefits.

- A total of 38 peanut-related metabolites were identified and validated across lipid, amino acid, carbohydrate, vitamin, peptide, and xenobiotic pathways, reflecting the lipid remodeling, peanut components, or host-microbial co-metabolism after peanut consumption. Seven metabolites were further associated with CHD incidence or mortality.
- A composite peanut MetSig based on 38 peanut-related metabolites was significantly associated with 16-23% lower CHD incidence or mortality among Black and White Americans, although the association was not observed in the Chinese or Hispanic/Latino populations studied.

## Introduction

Peanuts, although botanically classified as legumes, share a nutrient profile similar to that of many tree nuts, as they rich in protein, unsaturated fatty acids, fiber, vitamins, minerals, and phytochemicals (1). Epidemiologic studies and clinical trials have consistently demonstrated the cardiovascular benefits of nut and peanut consumption. In the Health Professionals Follow-Up Study (HPFS), Nurses’ Health Study (NHS), and NHS II, each 0.5 serving/day increase in total nut and peanut intake was associated with a 6% lower risk of coronary heart disease (CHD) (2). A pooled analysis of four US studies further reported an approximately 35% lower risk of CHD among individuals in the highest nut and peanut intake group (1). Nut and peanut consumption has also been inversely associated with several cardiovascular disease (CVD) risk factors, including elevated cholesterol, oxidative stress, inflammation, and impaired vascular reactivity (1,3). Furthermore, in our previous study of more than 200,000 participants across three cohorts—the Southern Community Cohort Study (SCCS), Shanghai Women’s Health Study (SWHS), and Shanghai Men’s Health Studies (SMHS)—we found that nut and peanut intakes were inversely associated with total mortality across all three cohorts and racial/ethnic groups (Black, White, and Chinese), with the associations largely driven by lower CVD mortality (4).

However, the metabolic underpinnings of peanut’s cardiovascular benefits are not fully understood. Bioactive compounds in peanuts may be absorbed in the small intestine and directly exert health benefits. Alternatively, those compounds may bind to indigestible components of the food matrix, such as dietary fiber, and reach the colon, where they are metabolized by the gut microbiota into new compounds, such as short-chain fatty acids, that may have health benefits (5). By measuring hundreds to thousands of small-molecule metabolites in biological samples, metabolomics can provide a comprehensive picture of metabolic responses to dietary intake and link them to disease outcomes, thereby serving as a powerful tool for mechanistic investigation, biomarker discovery, and potentially precision nutrition.

To date, few studies have examined circulating metabolites associated with habitual peanut consumption, and none have developed a metabolite signature (MetSig) of peanut consumption and evaluated its association with incident CHD. A cross-sectional study of 1,099 adults from HPFS, NHS, and NHS II identified 17 lipid metabolites associated with total nut intake (6). Among these, diacylglycerol, cholesterol ester, and triglyceride were inversely associated with nut intake, consistent with the beneficial effects of nuts on blood lipids (7). Regarding small-molecule metabolites, a recent review found that nut and peanut intake was associated with higher levels of tryptophan betaine, an indole alkaloid, and 4-vinylphenol sulfate, a xenobiotic derived from benzoate metabolism; however, the supporting evidence was rated as fair or poor (8). To address these research gaps, we conducted a two-stage prospective metabolomics study among multi-ethnic populations to identify and externally validate circulating metabolites associated with peanut consumption and CHD incidence or mortality. We further constructed MetSigs based on the validated peanut-related metabolites and evaluated their associations with CHD outcomes across cohorts.

## Methods

### Study participants

This two-stage metabolomics study was conducted within five cohorts: the SCCS, SWHS, SMHS, Prostate, Lung, Colorectal, and Ovarian Cancer Screening Trial (PLCO), and Hispanic Community Health Study/Study of Latinos (HCHS/SOL); the study flow chart was presented in **Supplementary Figure 1**. The study designs of these five cohorts have been described in detail previously (9–13). Briefly, the SCCS enrolled 84,735 adults aged 40–79 years from 12 southeastern states in the US between 2002 and 2009; most participants were Black/African American and had low incomes (9). The SWHS and SMHS are two prospective cohorts in Shanghai, China, that enrolled 74,940 women and 61,480 men aged 40–74 years during 1996– 2002 and 2002–2006, respectively (10,11). PLCO is a randomized, controlled trial that assigned approximately 155,000 participants (50% men; 85% White; aged 55–74 years) to the control arm or the cancer screening intervention arm from 1993 to 2001 (13). HCHS/SOL is a prospective, population-based cohort study of 16,415 Hispanic/Latino adults aged 18-74 years who were enrolled during 2008–2011 from 4 US communities (Bronx, NY; Chicago, IL; San Diego, CA; and Miami, FL) (12). At baseline, all cohorts collected comprehensive information on sociodemographic characteristics, diet, lifestyle factors, and medical conditions, as well as blood samples.

The discovery stage used data from a nested case-control study of incident CHD within SCCS, SWHS, and SMHS (14). Participants were eligible if they (1) had available baseline plasma samples and data on fasting time and time between sample collection and laboratory processing; (2) reported no antibiotic use or cold/flu symptoms during the 7 days before blood collection; (3) had no baseline history of CHD, stroke, heart failure, atherosclerosis, chronic kidney disease, or cancer; and (4) in SCCS, met Centers for Medicare & Medicaid Services (CMS) eligibility and had at least two claims between cohort enrollment and December 2016 to facilitate CHD adjudication or, in SWHS/SMHS, had medical records available through December 2016. In each race group (i.e., Black, White, and Chinese), we randomly selected 300 incident CHD cases and 300 controls who were free of CVD and cancer at the corresponding case’s diagnosis date. Cases and controls were matched on sex, enrollment age (±2 years), fasting duration (±2 hours), and the interval between sample collection and laboratory processing (±4 hours). After excluding participants whose samples failed quality control (N = 8) or whose peanut consumption data were missing (N = 52), 1,740 participants remained for the discovery analysis.

The validation stage used data from four nested case-control studies of cancer risk with metabolomics data within the PLCO intervention arm (N=2,725) and a subset of HCHS/SOL participants with baseline blood metabolites data (N=6,180) (15,16). All selected PLCO participants were cancer-free before blood collection. We further excluded PLCO participants with missing peanut consumption data or implausible daily energy intake (<600 or >8,000 kcal/day; N = 130) and those with self-reported CHD or stroke at baseline (N = 280), leaving 2,315 participants. In HCHS/SOL, we excluded participants with cancer or CVD at baseline (N = 918) and those with missing dietary data or implausible daily energy intake (<600 or >8,000 kcal/day; N = 98), leaving 5,164 participants. In addition, the peanut–metabolite analysis was restricted to participants with non-missing peanut consumption data (N = 2,188).

The SCCS, SWHS, SMHS, PLCO, and HCHS/SOL had institutional review board (IRB) approval from all participating institutions, and the present study was approved by the IRB of Vanderbilt University Medical Center. All participants provided written informed consent.

### Peanut Consumption Assessment

In SCCS, dietary intake information was collected at baseline using an 89-item Food Frequency Questionnaire (FFQ) designed to capture food commonly consumed in the southeastern US (17). Participants reported their usual consumption of “peanuts and other nuts” and “peanut butter” in the past 12 months, with frequency responses ranging from “never” to “2 or more times per day” (18). Intake (g/day) was calculated by multiplying consumption frequency by race- and sex-specific average portion sizes derived from NHANES and the USDA Continuing Survey of Food Intakes by Individuals among non-Hispanic White and Black adults aged 30–84 years residing in the southern United States (18,19). Peanut and peanut butter intakes were converted from grams per day to servings per day using the following definitions: one serving of peanuts (1 oz) = 28 g and one serving of peanut butter (2 tablespoons) = 32 g. Based on NHANES and Continuing Survey of Food Intakes data during 2009 –2010, peanuts were estimated to account for 50% of total nut consumption among adults in the southern United States (20). Total peanut intake (servings/day) was therefore calculated as 50% of the reported “peanuts and other nuts” intake plus the reported peanut butter intake.

SWHS and SMHS used similar validated FFQs with 77 and 87 items, respectively, that captured foods commonly consumed in urban Shanghai, including peanuts (21,22). Participants reported consumption frequency (five categories, from daily to never) and amount consumed per occasion in the past 12 months. Daily nutrient intakes were calculated from the FFQs using food-specific nutrient values from the China Food Composition Tables 2002 (23). Peanut intake was calculated in grams per day and converted to servings per day using the definitions above.

In PLCO, participants in the intervention arm were offered a 137-item FFQ at baseline. The questionnaire assessed dietary intake during the previous 12 months using 10 frequency categories ranging from “never” to “2 or more times per day,” including consumption of peanuts and peanut butter. These intakes were converted to servings per day for analysis.

In HCHS/SOL, dietary intake was assessed using two 24-hour dietary recalls at baseline and a food propensity questionnaire (FPQ) administered at the 1-year follow-up (12). For participants reporting peanuts or peanut butter in either recall, we estimated total peanut intake (servings/day) as 50% of the mean daily intake of total nuts and seeds plus 80% of the mean daily intake of nut and seed butters across the two recalls. These weights were based on estimated contributions of peanuts and peanut butter to the respective food groups, informed by national dietary survey data (20) and a commercial report estimating that peanut butter accounted for 80% of the nut butter market (24). Participants reporting no peanuts or peanut butter in either recall were assigned an intake of zero only if they also reported consuming these foods “never” or “1–6 times per year” on the FPQ. Those reporting no peanuts or peanut butter in the recalls but >6 times per year intake on the FPQ were considered as having unknown intake and excluded from the analysis.

### Metabolite profiling

Metabolite profiling in the discovery participants has been described previously (14). Briefly, baseline plasma samples were retrieved from -80 °C freezers at the Vanderbilt Molecular Epidemiology Laboratory. Global metabolite profiling was performed by Metabolon Inc. (Morrisville, NC, USA) using ultra-high-performance liquid chromatography–tandem mass spectrometry (UHPLC-MS/MS) on the DiscoveryHD4 platform, following a standard assay protocol (25). Metabolites were identified by automated comparison of mass spectra features against a reference library of >4000 authenticated standard compounds, followed by visual quality-control review. Peaks were quantified as the area under the curve. Overall, 1502 metabolites were detected and quantified. The present analysis included 1,125 metabolites detected in ≥80% of samples. Missing values for each metabolite were imputed as one-half the minimum observed non-missing values. Metabolite concentrations were log-transformed and standardized as z scores (mean = 0; SD = 1).

Untargeted metabolite profiling using UHPLC-MS/MS at Metabolon was also performed in selected PLCO and HCHS/SOL participants (15,26). In PLCO, non-fasting blood samples collected at baseline or 1–2 years after baseline were used to quantify 2,099 metabolites across four nested case-control studies. Missing values were imputed using the observed minimum for each metabolite; metabolite values were then log-transformed and standardized to a mean of 0 and an SD of 1. In HCHS/SOL, fasting blood samples were collected at baseline, and 1,136 metabolites were measured. Missing values were imputed as one-half the minimum observed value for each metabolite, after which values were transformed using a rank-based inverse normal transformation (approximately mean = 0; SD = 1).

### CHD ascertainment

In the nested case-control study within SCCS, SWHS, and SMHS, incident CHD events (acute myocardial infarction, coronary revascularization, and other CHD) and CHD deaths were identified through CMS claims and National Death Index (NDI) records in SCCS; CHD cases in SWHS and SMHS were initially identified through self-reported diagnoses at follow-up visits and subsequently confirmed by medical record review. In PLCO, CHD mortality was ascertained using the Annual Study Update form and periodic linkage to the NDI through December 31, 2022. Follow-up time was calculated from baseline to death, last contact, or December 31, 2022, whichever occurred first. In HCHS/SOL, incident CHD, defined as adjudicated myocardial infarction, was ascertained through December 31, 2021. Follow-up time was calculated from baseline to incident CHD, last contact, or December 31, 2021, whichever occurred first.

### Statistical analysis

In the discovery population, participant characteristics were summarized by tertiles of daily peanut intake within each racial group (Black, White, and Chinese) and compared using ANOVA or chi-square tests, as appropriate. Peanut intake was log-transformed, centered at the mean, and standardized by the corresponding SD for modeling. Peanut–metabolite associations were assessed using linear regression adjusted for fasting status; sociodemographic factors (age, sex, race, education, and income); lifestyle factors (smoking status, alcohol drinking status, physical activity, and diet quality); and metabolic health conditions (BMI and histories of diabetes, hypertension, and dyslipidemia). The Benjamini-Hochberg procedure was used to control the false discovery rate (FDR), with FDR < 0.10 considered statistically significant. Associations between peanut-related metabolites (FDR < 0.10) and CHD risk were evaluated using conditional logistic regression adjusted for age, education, income, lifestyle factors, metabolic health conditions, and family history of CHD. The FDR was calculated across the peanut-related metabolites, and FDR < 0.10 was considered statistically significant.

Peanut–metabolite and metabolite–CHD associations with FDR < 0.10 were selected for validation in PLCO and HCHS/SOL. Peanut intake was transformed as in the discovery analysis. Linear regression was used to assess associations between peanut intake and the selected metabolites, and Cox proportional hazards regression was used to assess associations between the selected metabolites and CHD incidence or mortality. PLCO models included study batch, case-control status, enrollment age, sex, race, education, smoking status, alcohol drinking status, vigorous physical activity, total energy intake, Healthy Eating Index (HEI), BMI, and baseline histories of diabetes and hypertension. HCHS/SOL models included age, sex, study field center, Hispanic/Latino background, educational attainment, income, smoking status, alcohol drinking status, total physical activity, total energy intake, HEI, BMI, and baseline histories of diabetes, hypertension, and hypercholesterolemia. An association was considered validated if its direction was consistent with the discovery result and P value <0.05 in either validation cohort. Associations of validated metabolites with CHD incidence or mortality in the discovery cohorts, PLCO, and HCHS/SOL were pooled using fixed-effects meta-analysis.

MetSigs were constructed separately in the SCCS and SWHS/SMHS using ridge regression based on validated peanut-related metabolites, accounting for cohort differences. Within each cohort, the MetSig was calculated as weighted sums of the validated metabolite values, with the ridge regression coefficients used as weights. The SCCS-derived and SWHS/SMHS-derived weights were then applied to the validation cohorts. Associations between the MetSigs and CHD incidence or mortality were evaluated using conditional logistic regression in the discovery cohorts and Cox proportional hazards regression in the validation cohorts. Stratified analyses among the discovery participants were conducted by enrollment age (dichotomized at median), sex (male, female), race (Black, White, Chinese), education (<high school, high school or more), income (low, middle-to-high), smoking (ever, never), alcohol drinking (yes, no), physical activity (tertile), HEI (tertile), obesity (BMI < or ≥30 kg/m^2^), and history of diabetes (yes, no), hypertension (yes, no), and dyslipidemia (yes, no). Sensitivity analysis was conducted to evaluate associations of metabolites with peanut and peanut butter intake separately in the SCCS. All statistical analyses were performed using R (version: 4.3.3).

## Results

### Participant characteristics

A total of 1,740 participants were included in the discovery analysis: 567 Black/African American, 575 White, and 598 Chinese adults (**Table 1**). Mean age was 55 years among Black and White Americans in the SCCS and 62 years among Chinese adults in the SWHS/SMHS. Mean (SD) peanut intake was 0.26 (0.37), 0.26 (0.32), and 0.08 (0.17) servings/day, respectively. Black and White participants with higher peanut intake were more likely to be male, have higher educational attainment, and have higher diet quality; Chinese participants with higher peanut intake were more likely to be male and current smokers (all *P* < 0.05). Across all three racial groups, age, income, alcohol intake, physical activity, BMI, and the prevalences of diabetes, hypertension, and dyslipidemia were comparable across peanut intake tertiles.

**Table 1.** Baseline characteristics of study participants across tertiles of peanut consumption (servings/day) in the SCCS and SWHS/SMHS.

|  | **Total<br>(N=1740)** | **SCCS** |  |  |  |  |  | **SWHS and SMHS** |  |  |
|  |  | **Black (N=567)** |  |  | **White (N=575)** |  |  | **Chinese (N=598)** |  |  |
|  |  | **T1 (N=191)<br>0-0.04<br>s/day** | **T3 (N=188)<br>0.21-1.97<br>s/day** | ***P-value*** | **T1 (N=194)<br>0-0.07<br>s/day** | **T3 (N=190)<br>0.26-1.97<br>s/day** | ***P-value*** | **T1 (N=200)<br>0-0.02<br>s/day** | **T3 (N=182)<br>0.06-1.89<br>s/day** | ***P-value*** |
|---|---|---|---|---|---|---|---|---|---|---|
| **Age, y** | 57.3 (9.06) | 54.8 (8.70) | 54.5 (8.48) | 0.573 | 55.3 (8.10) | 55.3 (8.75) | 0.99 | 61.9 (7.70) | 61.8 (8.34) | 0.357 |
| **Gender, n (%)** |  |  |  |  |  |  |  |  |  |  |
| Women | 873 (50.2%) | 107 (56.0%) | 80 (42.6%) | **0.0283** | 117 (60.3%) | 71 (37.4%) | **<0.001** | 115 (57.5%) | 74 (40.7%) | **0.00406** |
| Men | 867 (49.8%) | 84 (44.0%) | 108 (57.4%) |  | 77 (39.7%) | 119 (62.6%) |  | 85 (42.5%) | 108 (59.3%) |  |
| **Education, n (%)** |  |  |  |  |  |  |  |  |  |  |
| Less than high school | 769 (44.2%) | 85 (44.5%) | 63 (33.5%) | **0.0361** | 67 (34.5%) | 50 (26.3%) | 0.0736 | 135 (67.5%) | 101 (55.5%) | 0.176 |
| Completed high school | 550 (31.6%) | 70 (36.6%) | 60 (31.9%) |  | 82 (42.3%) | 81 (42.6%) |  | 39 (19.5%) | 44 (24.2%) |  |
| Vocational school or some college | 269 (15.5%) | 29 (15.2%) | 47 (25.0%) |  | 31 (16.0%) | 39 (20.5%) |  | 15 (7.5%) | 19 (10.4%) |  |
| College or graduate school | 152 (8.7%) | 7 (3.7%) | 18 (9.6%) |  | 14 (7.2%) | 20 (10.5%) |  | 11 (5.5%) | 18 (9.9%) |  |
| **Income, n (%)<sup>1</sup>** |  |  |  |  |  |  |  |  |  |  |
| Low | 817 (47.0%) | 122 (63.9%) | 115 (61.2%) | 0.958 | 122 (62.9%) | 109 (57.4%) | 0.768 | 41 (20.5%) | 37 (20.3%) | 0.542 |
| Middle | 848 (48.7%) | 65 (34.0%) | 67 (35.6%) |  | 62 (32.0%) | 72 (37.9%) |  | 148 (74.0%) | 139 (76.4%) |  |
| High | 75 (4.3%) | 4 (2.1%) | 6 (3.2%) |  | 10 (5.2%) | 9 (4.7%) |  | 11 (5.5%) | 6 (3.3%) |  |
| **Smoking Status, n (%)** |  |  |  |  |  |  |  |  |  |  |
| Never | 749 (43.0%) | 69 (36.1%) | 58 (30.9%) | 0.61 | 65 (33.5%) | 44 (23.2%) | 0.215 | 140 (70.0%) | 103 (56.6%) | **0.0482** |
| Former | 350 (20.1%) | 44 (23.0%) | 41 (21.8%) |  | 48 (24.7%) | 57 (30.0%) |  | 15 (7.5%) | 21 (11.5%) |  |
| Current | 641 (36.8%) | 78 (40.8%) | 89 (47.3%) |  | 81 (41.8%) | 89 (46.8%) |  | 45 (22.5%) | 58 (31.9%) |  |
| **Alcohol intake, n (%)<sup>2</sup>** |  |  |  |  |  |  |  |  |  |  |
| None | 1094 (62.9%) | 106 (55.5%) | 89 (47.3%) | 0.119 | 115 (59.3%) | 94 (49.5%) | 0.0917 | 174 (87.0%) | 146 (80.2%) | 0.107 |
| Moderate | 465 (26.7%) | 59 (30.9%) | 69 (36.7%) |  | 63 (32.5%) | 74 (38.9%) |  | 17 (8.5%) | 21 (11.5%) |  |
| Heavy | 181 (10.4%) | 26 (13.6%) | 30 (16.0%) |  | 16 (8.2%) | 22 (11.6%) |  | 9 (4.5%) | 15 (8.2%) |  |
| **Physical activity, n (%)<sup>3</sup>** |  |  |  |  |  |  |  |  |  |  |
| Low | 572 (32.9%) | 67 (35.1%) | 54 (28.7%) | 0.459 | 69 (35.6%) | 60 (31.6%) | 0.888 | 65 (32.5%) | 60 (33.0%) | 0.996 |
| Middle | 596 (34.3%) | 62 (32.5%) | 64 (34.0%) |  | 63 (32.5%) | 65 (34.2%) |  | 69 (34.5%) | 61 (33.5%) |  |
| High | 572 (32.9%) | 62 (32.5%) | 70 (37.2%) |  | 62 (32.0%) | 65 (34.2%) |  | 66 (33.0%) | 61 (33.5%) |  |
| **Diet quality, n (%)<sup>4</sup>** |  |  |  |  |  |  |  |  |  |  |
| Low | 573 (32.9%) | 68 (35.6%) | 37 (19.7%) | **0.0038** | 95 (49.0%) | 59 (31.1%) | **<0.001** | 70 (35.0%) | 52 (28.6%) | 0.17 |
| Middle | 594 (34.1%) | 66 (34.6%) | 72 (38.3%) |  | 56 (28.9%) | 53 (27.9%) |  | 76 (38.0%) | 63 (34.6%) |  |
| High | 573 (32.9%) | 57 (29.8%) | 79 (42.0%) |  | 43 (22.2%) | 78 (41.1%) |  | 54 (27.0%) | 67 (36.8%) |  |
| **BMI, kg/m2** | 28.4 (6.79) | 30.9 (7.20) | 29.8 (7.10) | 0.368 | 31.1 (7.16) | 29.4 (6.59) | 0.0582 | 24.3 (3.51) | 24.5 (3.03) | 0.149 |
| **Diabetes, n (%)** |  |  |  |  |  |  |  |  |  |  |
| No | 1357 (78.0%) | 131 (68.6%) | 132 (70.2%) | 0.725 | 143 (73.7%) | 142 (74.7%) | 0.0716 | 172 (86.0%) | 159 (87.4%) | 0.821 |
| Yes | 383 (22.0%) | 60 (31.4%) | 56 (29.8%) |  | 51 (26.3%) | 48 (25.3%) |  | 28 (14.0%) | 23 (12.6%) |  |
| **Hypertension, n (%)** |  |  |  |  |  |  |  |  |  |  |
| No | 813 (46.7%) | 62 (32.5%) | 69 (36.7%) | 0.56 | 91 (46.9%) | 101 (53.2%) | 0.187 | 104 (52.0%) | 117 (64.3%) | 0.0524 |
| Yes | 927 (53.3%) | 129 (67.5%) | 119 (63.3%) |  | 103 (53.1%) | 89 (46.8%) |  | 96 (48.0%) | 65 (35.7%) |  |
| **Dyslipidemia, n (%)** |  |  |  |  |  |  |  |  |  |  |
| No | 1238 (71.1%) | 127 (66.5%) | 134 (71.3%) | 0.145 | 111 (57.2%) | 112 (58.9%) | 0.195 | 184 (92.0%) | 162 (89.0%) | 0.604 |
| Yes | 502 (28.9%) | 64 (33.5%) | 54 (28.7%) |  | 83 (42.8%) | 78 (41.1%) |  | 16 (8.0%) | 20 (11.0%) |  |

<sup>1</sup> Annual household income <\$15 000, \$15 000 to <\$50 000, and ≥\$50 000 for low, middle, and high levels, respectively, in White and Black Americans; annual income per capita <¥6000, ¥6000 to <¥10 000, and ≥¥10 000 for low, middle, and high levels, respectively, in Chinese men; annual household income <¥4000, ¥4000 to <¥8000, and ≥¥8000 for low, middle, and high levels, respectively, in Chinese women.
<sup>2</sup> Alcohol intake was grouped as none, moderate (>0 to ≤2 drinks per day in men or >0 to ≤1 drink per day in women; 1 drink=14 g ethanol), and heavy drinking (>2 drinks per day in men or >1 drink per day in women).
<sup>3</sup> Categories of diet quality were based on tertiles of Healthy Eating Index-2010 in White and Black Americans and Chinese Food Pagoda among Chinese participants.
<sup>4</sup> Categories of physical activity were based on tertiles of total metabolic equivalent hours per week.

The validation analysis included 2,315 PLCO participants and 5,164 HCHS/SOL participants (**Supplementary Table 1**). PLCO participants had a mean age of 63.0 (SD: 5.1) years; 44.6% were male, and 91.5% were White Americans. HCHS/SOL participants had a mean age of 47.0 (SD: 13.1) years and 40.9% were male. Mean (SD) combined peanut and peanut butter intake was 0.23 (0.48) servings/day in PLCO and 0.27 (0.63) servings/day in HCHS/SOL.

### Discovery

At FDR < 0.10, 75 metabolites were significantly associated with peanut intake in the combined discovery cohorts, 64 in SCCS, and 10 in SWHS/SMHS (8 of which overlapped with SCCS), yielding 92 unique metabolites across the three analyses (**Figure 1a**). The majority were lipids (n=43), followed by amino acids (n=15), xenobiotics (n=8), carbohydrates (n=3), cofactors and vitamins (n=2), nucleotides (n=2), peptides (n=1), and 18 were unnamed metabolites. The strongest positive associations among named metabolites were observed for tryptophan betaine (β = 0.36), lignoceroylcarnitine (C24; β = 0.17), behenoylcarnitine (C22; β = 0.14), and lignoceroyl sphingomyelin (d18:1/24:0; β = 0.13), whereas gamma-glutamylvaline showed the strongest inverse association (β = -0.18). To assess whether peanut and peanut butter had similar metabolite profiles, we conducted a sensitivity analysis. The β coefficients for associations of the identified 92 metabolites with peanut and peanut butter intake were highly correlated (r = 0.82, *P* < 0.0001; **Supplementary Figure 2**), indicating consistent peanut-metabolite associations across peanut sources.

**Figure 1.**
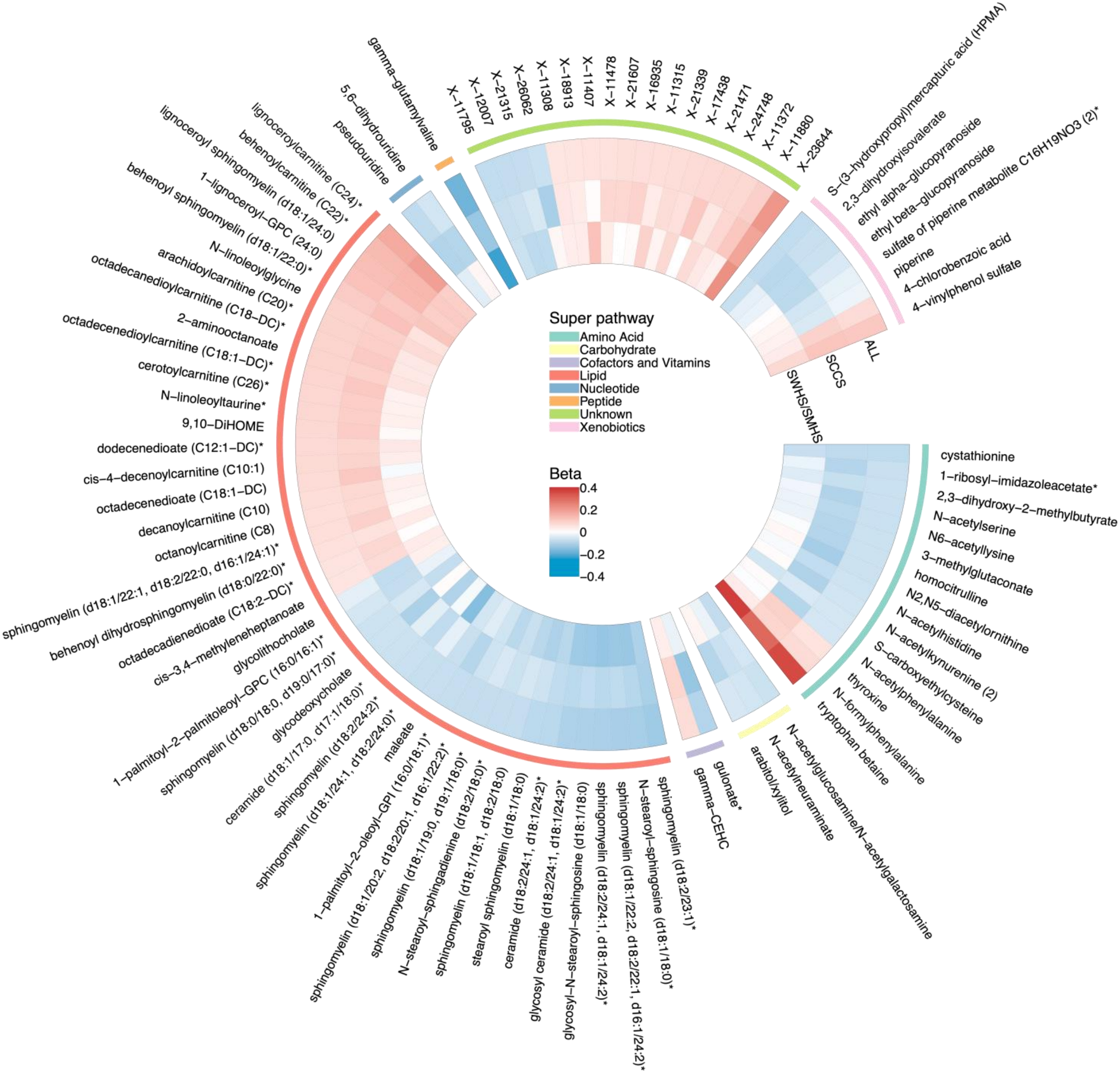
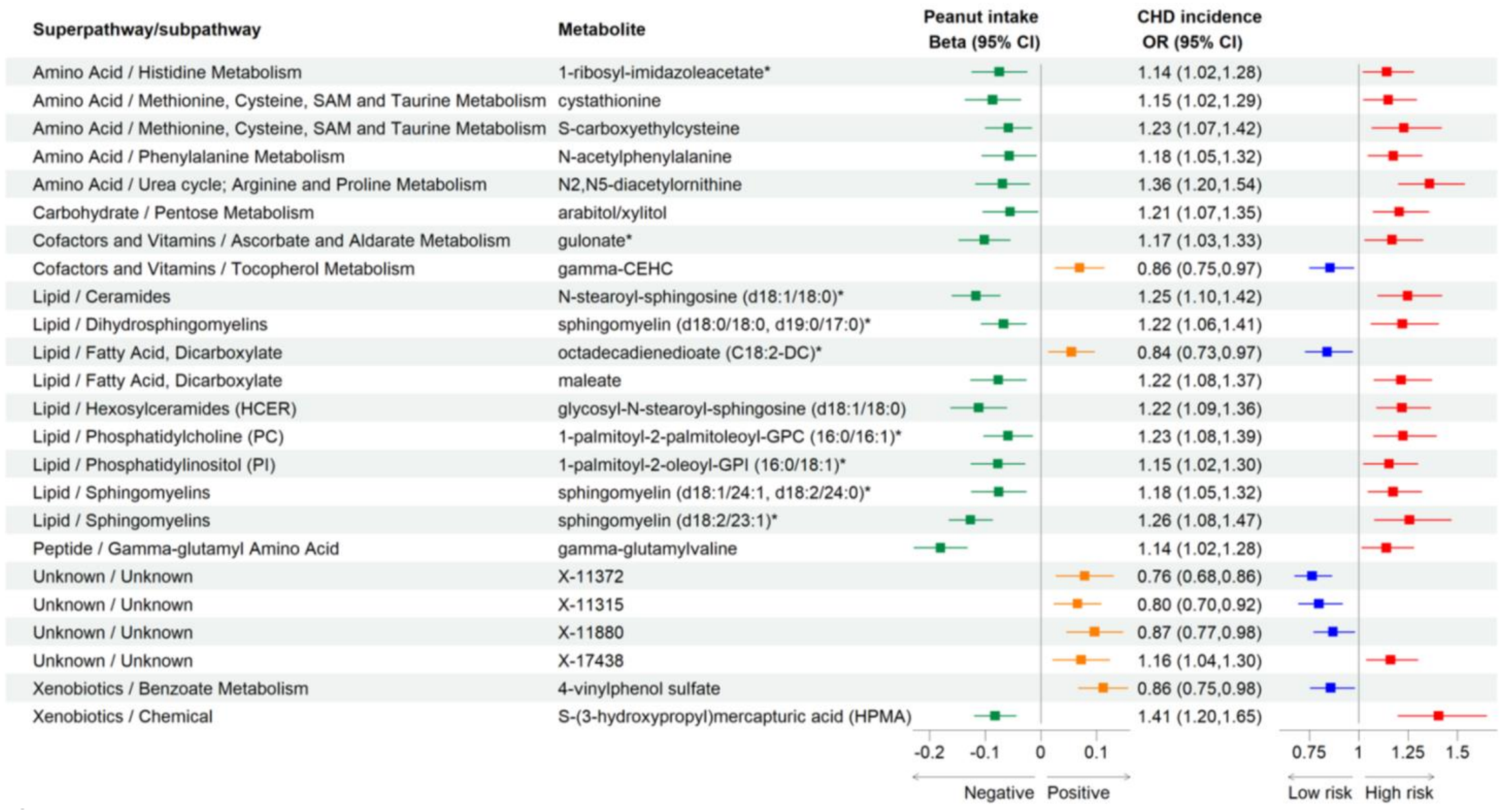
Discovery of peanut-related metabolites and their significant associations with CHD incidence. **a. Ninety-two peanut-related metabolites identified in SCCS and SWHS/SMHS** Adjusted for fasting status, age, sex, race, education, income, smoking status, alcohol drinking status, physical activity, diet quality, BMI, and history of diabetes, hypertension, and dyslipidemia. **b. Twenty-four peanut-related metabolites significantly associated with CHD incidence** Adjusted for age, education, income, smoking status, alcohol drinking status, physical activity, diet quality, BMI, history of diabetes, hypertension, and dyslipidemia, and family history of CHD.

Of the 92 peanut-related metabolites, 24 were significantly associated with CHD risk (all FDR<0.10; **Figure 1b**). Twenty-three of the 24 metabolites showed directionally concordant associations: peanut intake was positively associated with six metabolites related to lower CHD risk (ORs=0.76 to 0.87 per 1-SD increase) and inversely associated with 17 metabolites related to higher CHD risk (ORs=1.14 to 1.41). Among them, the strongest associations with lower CHD risk were observed for two unnamed metabolites: X-11372 (0.76 [0.68, 0.86]) and X-11315 (0.80 [0.70, 0.92]); the strongest associations with higher CHD risk were observed for S-(3-hydroxypropyl) mercapturic acid (HPMA; OR [95%CI]: 1.41 [1.20, 1.65]), N2,N5-diacetylornithine (1.36 [1.20, 1.54]), and sphingomyelin (d18:2/23:1; 1.26 [1.08, 1.47]).

### Validation

Among the identified 92 peanut-related metabolites, 38 were replicated externally (*P*<0.05 in either PLCO or HCHS/SOL; **Figure 2a**). Of these, 32 were replicated in HCHS/SOL, 20 in PLCO, and 14 in both cohorts. They included 22 lipids (12 sphingomyelins, three phospholipids, three fatty acid–related metabolites, two glycosyl ceramides, and two secondary bile acids); two amino acids (N-acetylkynurenine [2] and tryptophan betaine); two carbohydrates (N-acetylglucosamine/N-acetylgalactosamine and arabitol/xylitol); one vitamin E metabolite (gamma-CEHC); one peptide (gamma-glutamylvaline); two xenobiotics (4-vinylphenol sulfate and ethyl alpha-glucopyranoside); and eight unnamed metabolites.

**Figure 2.**
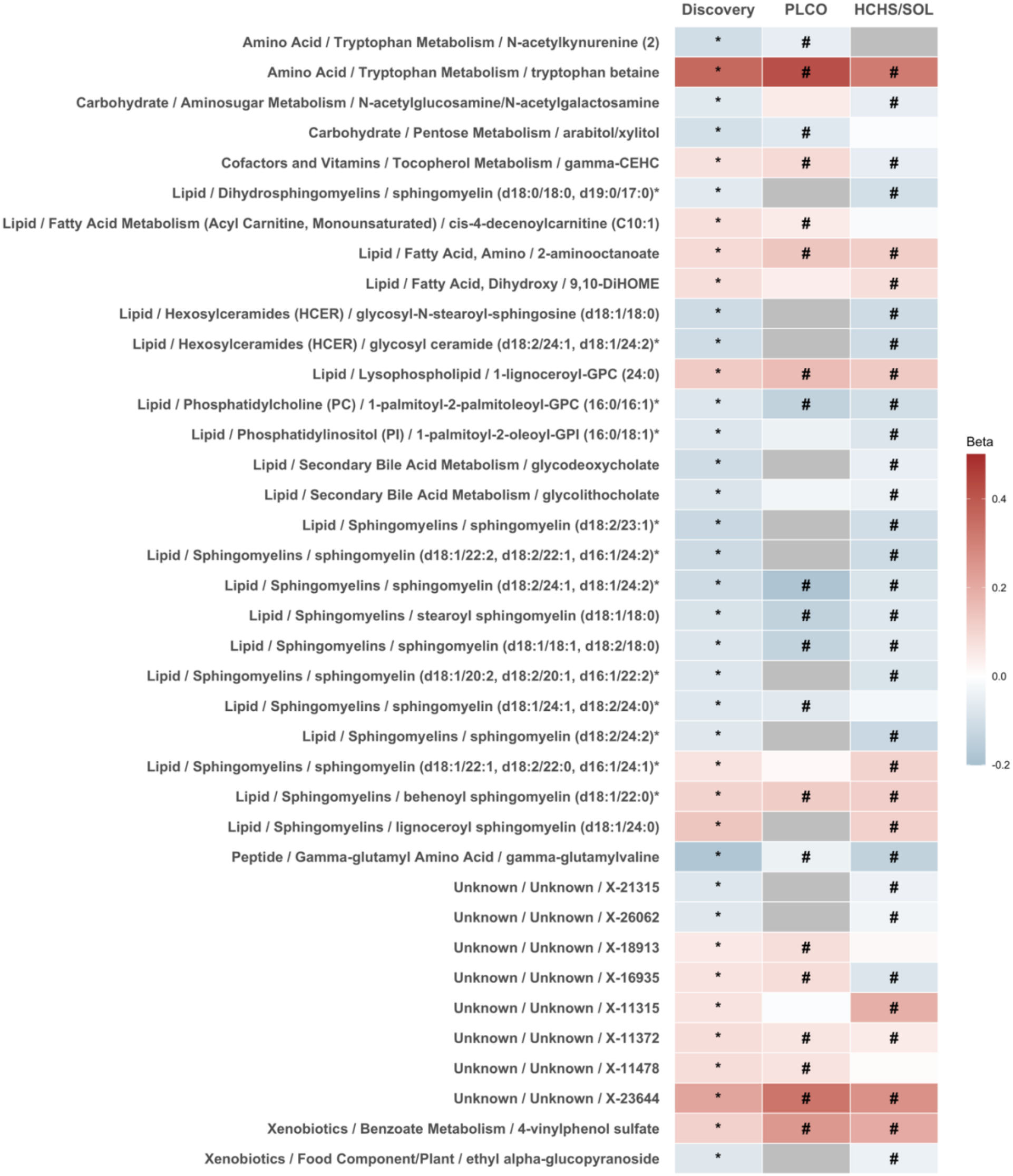
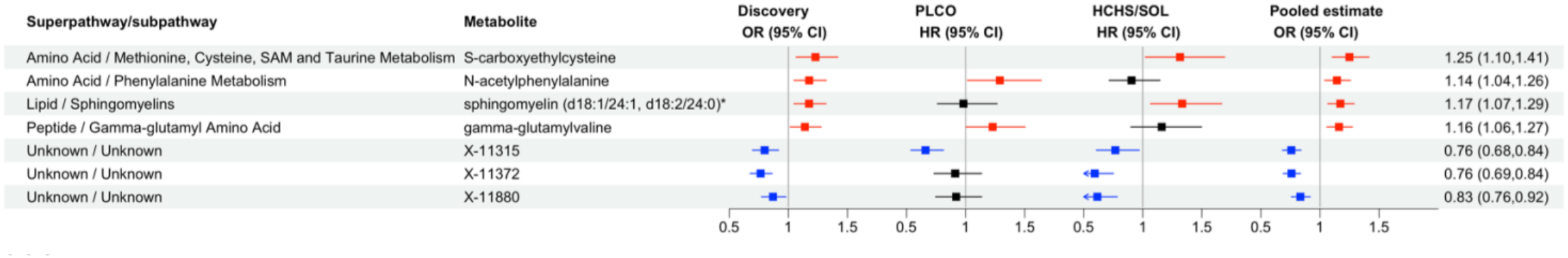
Validation of peanut-related metabolites and their significant associations with CHD incidence or mortality. **a. Thirty-eight peanut-related metabolites validated in PLCO and/or HCHS/SOL** **b. Seven peanut-related metabolites validated for associated with CHD incidence or mortality** Adjustment (PLCO): study batch, case-control status, age, sex, race, educational attainment, smoking status, alcohol drinking, vigorous activity, daily caloric intake, HEI, BMI, and history of diabetes and hypertension at baseline; Adjustment (HCHS/SOL): age, sex, study field, Hispanic/Latino background, educational attainment, income, smoking status, alcohol drinking, total physical activity, sitting hours, daily caloric intake, HEI, BMI, and history of diabetes, hypertension, and hypercholesterolemia at baseline.

During mean follow-up periods of 20.1 years in PLCO and 11.4 years in HCHS/SOL, 87 CHD deaths and 81 incident CHD cases were documented, respectively. Among the 24 metabolites associated with CHD risk in the discovery stage, seven metabolites were replicated for their associations with CHD incidence or mortality in PLCO or HCHS/SOL (*P*<0.05; **Figure 2b**). These included S-carboxyethylcysteine (pooled OR [95%CI]: 1.25 [1.10, 1.41]), N-acetylphenylalanine (1.14 [1.04, 1.26]), sphingomyelin (d18:1/24:1, d18:2/24:0; 1.17 [1.07, 1.29]), gamma-glutamylvaline (1.16 [1.06, 1.27]), and three unnamed metabolites (including X-11372 and X-11315 with pooled OR range: 0.76 to 0.83).

### Peanut MetSig

To characterize the overall metabolite profile associated with peanut intake, MetSigs were constructed separately in SCCS and SWHS/SMHS based on 38 validated peanut-related metabolites (**Supplementary Table 2**). The SCCS-derived and SWHS/SMHS-derived MetSigs were strongly correlated with each other (r = 0.84 in SCCS and 0.78 in SWHS/SMHS). The cohort-specific MetSigs were significantly correlated with peanut intake (r= 0.44 in SCCS and 0.47 in SWHS/SMHS), with correlations ranging from 0.43 to 0.59 across sociodemographic, lifestyle, and metabolic health subgroups (all *P* < 0.001; **Supplementary Table 3**). Peanut intake itself showed an inverse, but not statistically significant association with CHD risk (OR [95%CI]: 0.91 [0.81, 1.02] overall, 0.94 [0.82, 1.08] in SCCS, and 0.85 [0.71, 1.02] in SWHS/SMHS). In comparison, the cohort-specific peanut MetSig was significantly associated with a 16% lower CHD risk in SCCS (0.84 [0.73, 0.97]), although the association was not significant in SWHS/SMHS (0.97 [0.82, 1.16]) and was borderline significant in all participants (0.86 [0.74,1.00]; **Figure 3**). Similar results were observed when the MetSigs were applied across cohorts: the SWHS/SMHS-derived MetSig was inversely associated with CHD incidence in SCCS (0.83 [0.72, 0.96]), whereas the SCCS-derived MetSig was not significantly associated with CHD incidence in SWHS/SMHS (0.98 [0.82, 1.17]). In subgroup analyses among all discovery participants, the inverse association between peanut MetSig and CHD was more pronounced among participants with obesity (0.75 [0.60, 0.93]), hypertension (0.70 [0.58, 0.86], or dyslipidemia (0.53 [0.41, 0.68]) compared to those without (all *P* for interaction<0.05; **Figure 3**).

**Figure 3.**
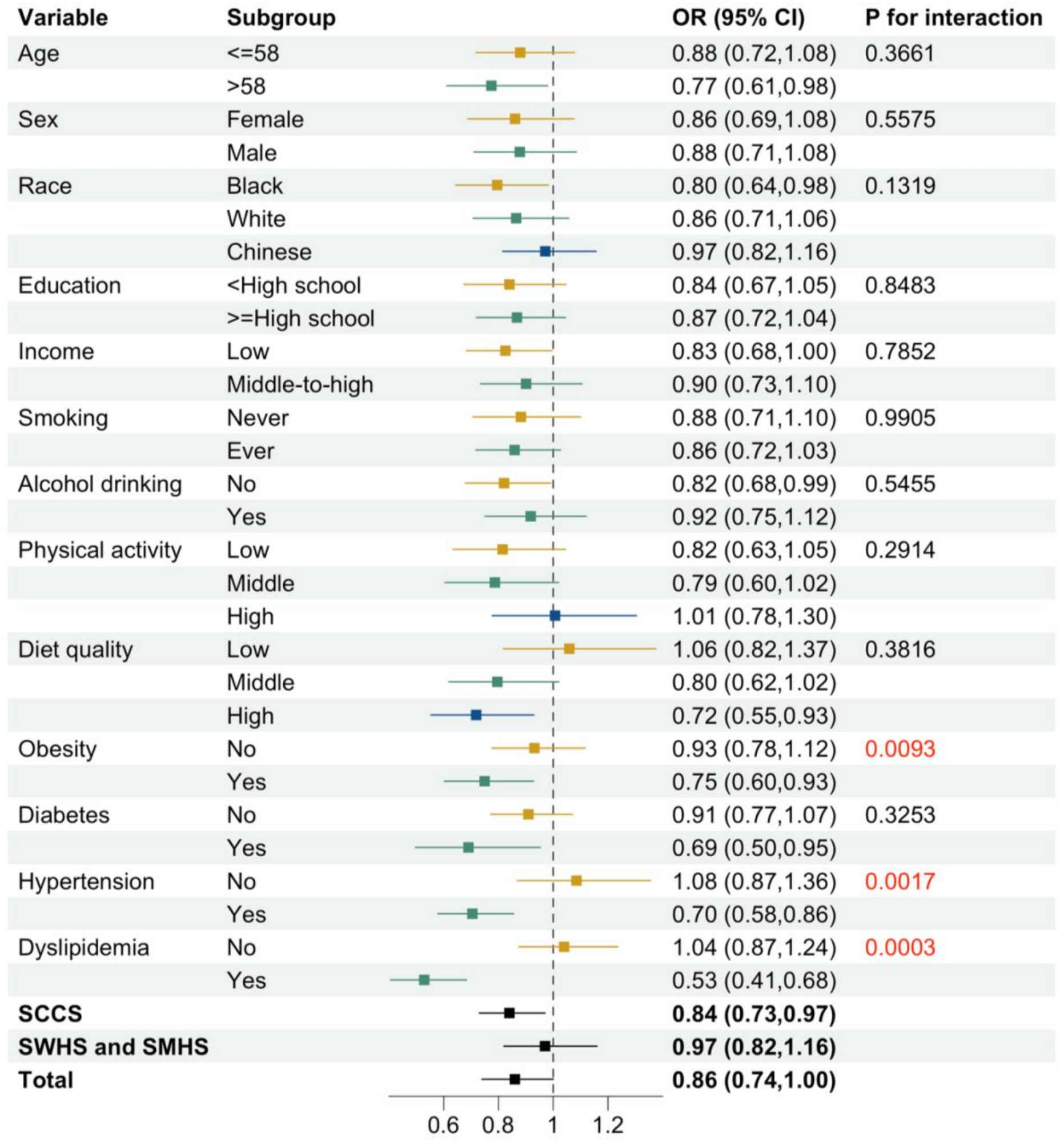
Association between peanut-MetSig and CHD incidence among all discovery participants and by subgroup. Peanut-MetSig was constructed based on 38 validated peanut-related metabolites separately in SCCS and SWHS/SMHS using ridge regression. Subgroup analyses were mutually adjusted for fasting status, age, sex, race, education, income, smoking status, alcohol drinking, physical activity status, HEI, BMI, history of diabetes, hypertension, and dyslipidemia at baseline, and/or family history of CHD.

In external validation, 26 and 37 metabolites were available to construct MetSigs in PLCO and HCHS/SOL, respectively. Both the SCCS-derived and SWHS/SMHS-derived MetSigs were significantly correlated with peanut intake in PLCO (r = 0.37 and 0.41) and HCHS/SOL (r = 0.45 and 0.46). In PLCO, both MetSigs showed inverse associations with CHD mortality, although only the SCCS-derived MetSig was statistically significant (OR [95%CI]: 0.77 [0.63, 0.94]; SWHS/SMHS-derived MetSig: 0.89 [0.73, 1.08]). Neither the SCCS-derived nor the SWHS/SMHS-derived MetSig was significantly associated with CHD risk in HCHS/SOL, a Hispanic/Latino population (1.06 [0.82, 1.36] and 0.99 [0.77, 1.27], respectively).

## Discussion

In this two-stage metabolomics study of nearly 10,000 participants from four racial and ethnic groups (Black/African American, White, Chinese, and Hispanic/Latino populations) across five prospective cohorts (discovery stage: SCCS and SWHS/SMHS; validation stage: PLCO and HCHS/SOL), we identified and replicated 38 peanut-related metabolites spanning multiple metabolic pathways, including lipids, amino acids, carbohydrates, vitamins, peptides, and xenobiotics. Most were lipids, particularly sphingomyelins, suggesting that lipid metabolism may play a prominent role in the cardiovascular effects of peanut consumption. Seven metabolites were further replicated for their significant associations with CHD incidence or mortality. Based on 38 validated peanut-related metabolites, the SCCS-derived MetSig was significantly associated with a lower risk of incident CHD in SCCS and CHD mortality in PLCO, while the SWHS/SMHS-derived MetSig showed inverse but nonsignificant associations with CHD outcomes in SWHS/SMHS, PLCO, and HCHS/SOL. The inverse MetSig–CHD association was more pronounced among individuals with pre-existing metabolic conditions. Collectively, these findings identify a reproducible metabolite profile associated with habitual peanut consumption and provide potential mechanistic insights into how peanut intake may contribute to cardiovascular health, while highlighting heterogeneity across populations and metabolic conditions.

### Peanut-related metabolites

The predominant validated peanut-related metabolites in our study were involved in lipid metabolism, including 12 sphingomyelins, three phospholipids, three fatty acid–related metabolites, two glycosylceramides, and two secondary bile acids, suggesting extensive remodeling of circulating lipid metabolites following peanut consumption. Notably, the direction of association differed among individual sphingomyelins (SM) species: the long-chain SM species (C18:0) was inversely associated with peanut intake, whereas several saturated very-long-chain SMs, including behenoyl SM (C22:0) and lignoceroyl SM (C24:0), were positively associated. This pattern aligns well with a previous lipidomic analysis in the NHS, NHS II, and HPFS, which similarly found an inverse association of nut and peanut intake with C18:0 SM and positive associations with C22:0 and C24:0 SM (6). Sphingomyelins are major membrane sphingolipids that can be metabolically interconverted with ceramides and participate in membrane organization and cellular signaling. Emerging prospective evidence indicates that associations of circulating SM and ceramide species with cardiovascular outcomes depend on their fatty acid chain lengths and saturation (27–29). In particular, C16:0- and C18:0-containing ceramides and SMs may promote apoptosis and inflammation and have generally been associated with a higher risk of cardiovascular events or mortality, whereas several saturated very-long-chain species, particularly C22:0 and C24:0, have been associated with a lower risk (27–29). Several other lipid findings were also consistent with previous studies of tree nuts and healthy dietary patterns. For example, significant changes in phospholipids was also observed with nut and peanut consumption in the NHS, NHS II, and HPFS and with walnut consumption in the PREDIMED study (6,30). The positive associations of the fatty acid–related metabolites (2-aminooctanoate and 9,10-DiHOME) with peanut intake were consistent with increases observed after pistachio supplementation (31). The two glycosylceramides identified in our study—glycosyl-N-stearoyl-sphingosine (d18:1/18:0) and glycosylceramide (d18:2/24:1, d18:1/24:2)—were also inversely associated with a protein-rich dietary pattern in the OmniHeart trial, in which nuts, seeds, and legumes were major contributors to plant protein intake (32). Our inverse associations with glycodeoxycholate and glycolithocholate were also supported by a walnut-feeding trial that reported reductions in their unconjugated parent secondary bile acids, deoxycholic acid and lithocholic acid (33). Although botanically distinct, peanuts and tree nuts have broadly similar nutrient profiles and may affect shared metabolic pathways involving sphingolipid and phospholipid remodeling, fatty acid metabolism, glycosphingolipid pathways, and secondary bile acid metabolism.

Beyond lipids, the validated peanut-related metabolites also spanned amino acid, carbohydrate, vitamin, peptide, and xenobiotic pathways and largely reflected peanut components or host-microbial co-metabolism. Among these metabolites, tryptophan betaine (an indole alkaloid found in peanuts and legumes) and 4-vinylphenol sulfate (a conjugated gut microbial metabolite of peanut phenolic compounds) have repeatedly shown positive associations with nut and peanut intake in previous studies (8,34–36). In addition, we also identified a positive association between peanut intake and vitamin E metabolite gamma-CEHC, the primary metabolite of gamma-tocopherol, a major tocopherol isoform in peanuts; both gamma-tocopherol and gamma-CEHC have documented antioxidant and anti-inflammatory properties (37). Several inversely associated metabolites in our study were also of interest. N-acetylkynurenine reflects activity of the tryptophan-kynurenine pathway, which has been implicated in vascular inflammation and CVD risk (38). The carbohydrate metabolite N-acetylglucosamine/N-acetylgalactosamine may reflect glycoprotein glycosylation, a process underlying the inflammatory biomarker GlycA (39). Gamma-glutamylvaline, a gamma-glutamyl dipeptide generated through gamma-glutamyl transferase (GGT)-mediated glutathione turnover, showed the strongest inverse association with peanut intake in our study (β =-0.18). Although studies specifically examining gamma-glutamylvaline are scarce, related gamma-glutamyl dipeptides, such as gamma-glutamyl-leucine, and GGT activity itself have been associated with oxidative stress and cardiometabolic risk (40,41). Collectively, our findings suggest that peanut intake may exert cardiovascular effects through antioxidant, anti-inflammatory, and gut-microbiota-dependent pathways.

### Peanut-related metabolites and CHD

Seven metabolites were further validated for their significant associations with CHD incidence or mortality, including four named metabolites—S-carboxyethylcysteine, N-acetylphenylalanine, sphingomyelin (d18:1/24:1 or d18:2/24:0), and gamma-glutamylvaline— all of which were associated with lower peanut intake and higher CHD risk (pooled ORs: 1.14 to 1.25). Previous metabolomics studies have also provided direct or indirect evidence linking N-acetylphenylalanine to coronary artery calcification and all-cause mortality (42,43), 24:1-containing sphingomyelin species to CHD risk and mortality (44–46), and gamma-glutamylvaline to pathways involving GGT activity, which has been associated with CVD risk (41); however, evidence directly linking S-carboxyethylcysteine to cardiovascular outcomes remains limited.

Several additional metabolites identified in our discovery stage, although not validated in PLCO or HCHS/SOL, have previously been associated with higher cardiovascular risk or mortality, including cystathionine (47), N2,N5-diacetylornithine (48), gulonate (48,49), N-stearoyl-sphingosine (d18:1/18:0) (50), glycosyl-N-stearoyl-sphingosine (d18:1/18:0) (50), and 1-palmitoyl-2-palmitoleoyl-GPC (16:0/16:1) (45).

### Peanut MetSig

Although self-reported peanut intake was not significantly associated with CHD risk (OR ∼ 0.85 to 0.94), the peanut MetSig, a weighted score comprising 38 validated peanut-related metabolites, showed significant inverse associations with incident CHD in SCCS and CHD mortality in PLCO (OR ∼ 0.77 to 0.84). This finding illustrates an important principle in nutritional metabolomics: circulating metabolite profiles may capture interindividual differences in dietary exposure and biological response, e.g., nutrient absorption, endogenous metabolism, and gut microbial co-metabolism that are not adequately reflected by self-reported intake, and hence improve precision in assessing exposure-outcome associations and inform biological mechanisms. The inverse association between the peanut MetSig and CHD was more pronounced among individuals with obesity, hypertension, or dyslipidemia, paralleling clinical trial evidence that nut consumption produces larger improvements in blood lipids among individuals with pre-existing metabolic conditions (7,51), and suggesting that the cardiometabolic benefits from peanut consumption may be more relevant to higher-risk individuals with greater potential for metabolic improvement.

On the other hand, neither the SCCS-derived nor SWHS/SMHS-derived peanut MetSig showed a significant association with CHD outcomes in the Chinese or Hispanic/Latino populations, highlighting potentially important population heterogeneity. Peanut intake was substantially lower and less variable among Chinese participants (mean: 0.08 servings/day) than among US participants (mean: 0.26 servings/day), which may have limited both statistical power and the range of exposure needed to detect metabolite–CHD associations in SWHS/SMHS. Differences in peanut preparation and food matrix may also influence peanut intake assessment and resulting metabolomic profile. In addition, population differences in genetic determinants of lipid and fatty acid metabolism and in gut microbiome composition may modify metabolic responses to peanut consumption. Circulating metabolomic profiles have been shown to differ systematically across racial and ethnic groups even after adjustment for dietary and lifestyle factors (52), potentially limiting the transportability of a metabolomic signature derived in one population to another. Collectively, these findings caution against assuming universal generalizability of diet-related metabolomic signatures and underscore the need for population-specific derivation and validation, particularly in populations that remain underrepresented in metabolomics research.

### Strengths and limitations

This study has several notable strengths. First, we used a two-stage discovery and validation design across five prospective cohorts comprising nearly 10,000 participants from four racial and ethnic groups, thereby reducing the likelihood of chance findings and enabling an assessment of cross-population generalizability. Second, untargeted, high-coverage metabolomic profiling identified a broad range of metabolites associated with peanut intake, spanning lipid, amino acid, carbohydrate, vitamin, peptide, and xenobiotic pathways. These data enabled the construction of peanut MetSig and the prospective evaluation of individual metabolites and the composite signature in relation to CHD outcomes, providing insight into potential biological pathways linking peanut consumption with cardiovascular health. Third, the participating cohorts collected extensive dietary, lifestyle, and clinical information, including overall diet quality, allowing us to distinguish the peanut-related metabolomic profile from broader healthy dietary patterns and to adjust for a wide range of potential confounders.

Several limitations should also be considered. First, the observational design precludes causal inference, and residual confounding and reverse causation cannot be excluded despite extensive covariate adjustment. Although we adjusted for overall diet quality, other dietary components correlated with peanut intake may have contributed to the observed metabolite profiles and their associations with CHD, limiting the specificity of these findings to peanut intake. Second, peanut intake and circulating metabolites were each assessed once at baseline, which cannot capture within-person changes over time and may reflect recent exposure more strongly than long-term habitual intake. Third, the dietary assessment methods (food-frequency questionnaires vs. 24-hour recalls) and blood collection conditions (e.g., fasting status) differed across cohorts, which may have introduced measurement error and contributed to the incomplete validation of some metabolites and associations across populations. Finally, several validated metabolites remain chemically unidentified, limiting their biological and mechanistic interpretation.

## Conclusion

In this large, two-stage study among racially, ethnically, and geographically diverse populations, we identified and validated circulating metabolites and a metabolomic profile associated with peanut consumption, spanning lipid, amino acid, carbohydrate, vitamin, peptide, and xenobiotic pathways. Several peanut-related metabolites were also significantly associated with CHD incidence or mortality. A composite peanut MetSig was associated with lower CHD incidence or mortality among Black and White Americans, with stronger inverse associations among individuals with pre-existing metabolic conditions, although the associations were not observed in the Chinese or Hispanic/Latino populations studied. These findings provide biological support for the cardiovascular benefits of peanut consumption. Future studies incorporating repeated measurements of peanut intake and circulating metabolites, intervention studies, causal inference approaches, and validation across diverse populations are needed to clarify the underlying mechanisms and determine the potential of peanut-related metabolomic signatures for CVD prevention.

## Author contributions

LW and DY designed the study. LW and YZ analyzed the data. LW drafted the manuscript. QQ, RK, BY, MD, BT, XOS, WZ, and DY contributed to the acquisition of data. All authors contributed to the interpretation of results and reviewing and editing the paper and approved the final version of the manuscript. DY had primary responsibility for final content.

## Acknowledgements

The authors thank the staff and participants of the SCCS, SWHS, SMHS, PLCO, and HCHS/SOL studies for their important contributions and the National Cancer Institute for providing access to PLCO data (Cancer Data Access System [CDAS] project number: PLCO-1820).

## Data Availability

Data described in the manuscript, code book, and analytic code will be made available upon request pending application to and approval by corresponding author and cohort committee.

