## Supplementary file for "Peanut Consumption, Circulating Metabolites, and Coronary Heart Disease: A Two-stage Prospective Metabolomic Study among Multi-ethnic Populations"


**Lei Wang *et al.***

### Supplementary Figure 1. Study flow chart

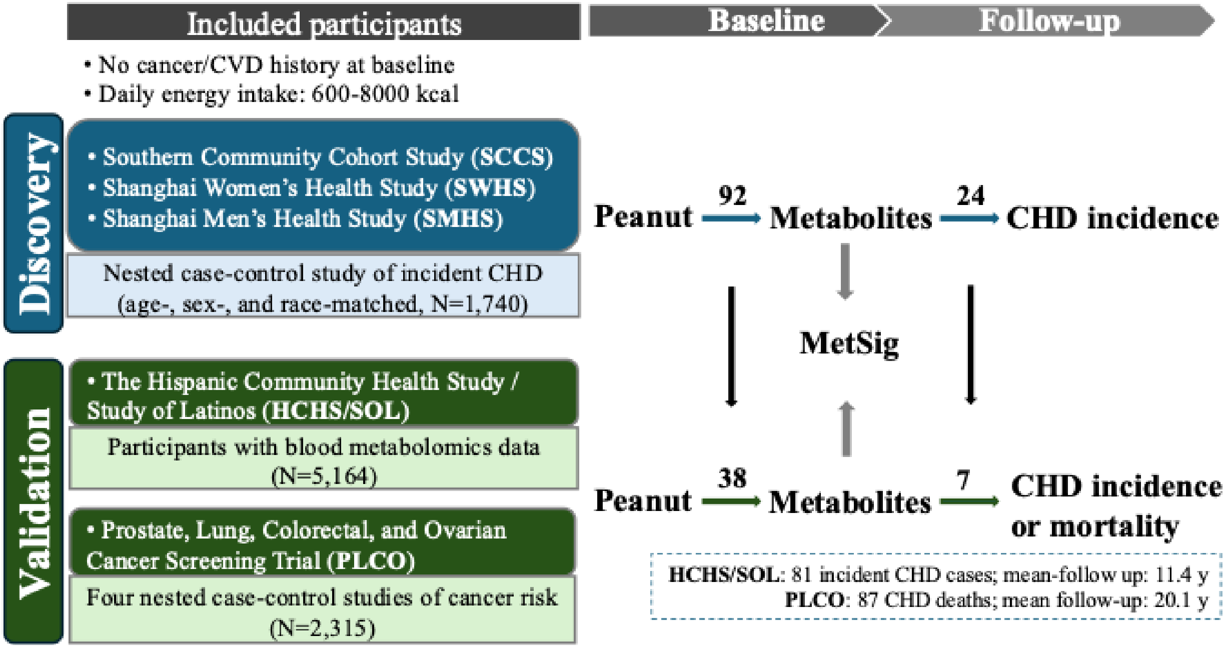

**Supplementary Figure 2. Correlations between associations of identified metabolites with peanut or peanut butter intake in the SCCS**

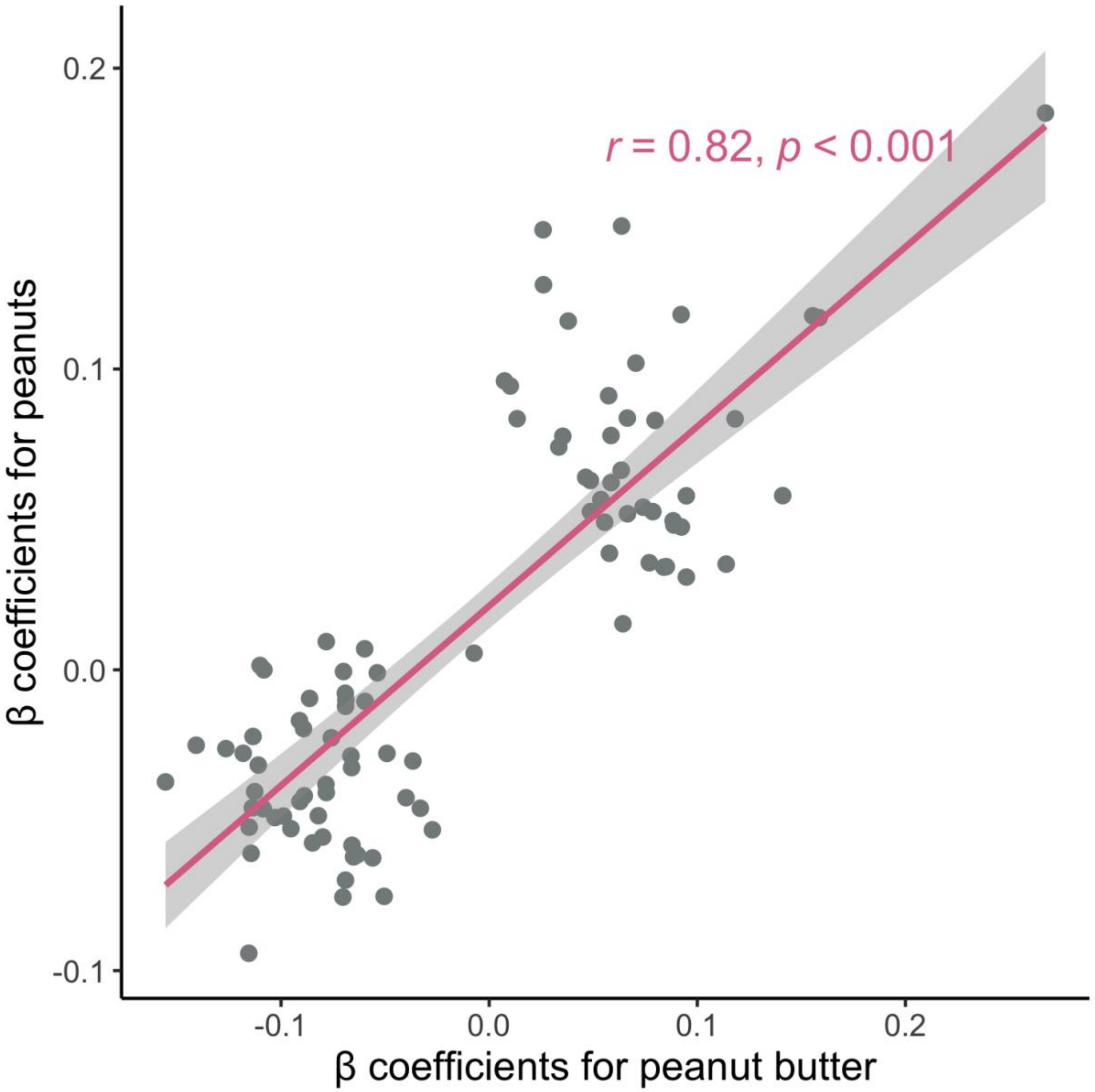

**Supplementary Table 1. Baseline characteristics of study participants included in the PLCO and HCHS/SOL**

| Baseline characteristics | PLCO (N=2,315) | SOL (N=5,164) |
| --- | --- | --- |
| **Peanut and peanut butter intake, servings/d** | 0.23 ± 0.48 | 0.27 ± 0.63 |
| **Enrollment age, years** | 63.0 ± 5.1 | 47.0 ± 13.1 |
| **Sex, Male, n (%)** | 1033 (44.6%) | 2110 (40.9%) |
| **Race, White, n (%)** | 2118 (91.5%) | / |
| **Educational attainment, n (%)** | | |
| Less than high school | 706 (30.5%) | 2004 (38.8%) |
| High school or equivalent | 288 (12.4%) | 1335 (25.9%) |
| More than high school | 1321 (57.1%) | 1825 (35.3%) |
| **Current smoker, n (%)** | 170 (7.3%) | 1044 (20.2%) |
| **Former/ current alcohol drinker, n (%)** | 1846 (79.7%) | 4109 (79.6%) |
| **Total physical activity, MET-hours/day** | / | 10.2 ± 16.0 |
| **Total energy intake, kcal/day** | 2050 ± 841 | 1833 ± 728 |
| **HEI** | 64.9 ±9.5 | 59.0 ± 14.0 |
| **BMI, $kg/m^2$** | 27.5 ± 4.8 | 29.6 ± 5.8 |
| **Prevalent medical conditions, n (%)** | | |
| Diabetes | 138 (6.0%) | 1057 (20.5%) |
| Hypertension | 718 (31.0%) | 1651 (32.0%) |
| Hypercholesterolemia | / | 2400 (46.5%) |

*Mean ± standard deviation for continuous variables and number (percentage) for categorical variables

### Supplementary Table 2. Metabolites and Weights in the Peanut MetSig

| CHEMICAL_NAME | CHEM_ID | weight_SCCS | weight_SWMHS |
| --- | --- | --- | --- |
| 9,10-DiHOME | 179 | 0.125082984 | -0.081239761 |
| stearoyl sphingomyelin (d18:1/18:0) | 1538 | -0.065569154 | -0.021983924 |
| glycodeoxycholate | 100000436 | -0.099710724 | -0.013510481 |
| glycolithocholate | 100001064 | -0.053063294 | 0.023277219 |
| gamma-glutamylvaline | 100001126 | -0.054282692 | -0.104758911 |
| tryptophan betaine | 100001743 | 0.258310558 | 0.417960211 |
| 4-vinylphenol sulfate | 100001755 | 0.007013421 | 0.128223018 |
| glycosyl-N-stearoyl-sphingosine (d18:1/18:0) | 100001882 | -0.008500368 | -0.062945734 |
| gamma-CEHC | 100002094 | -0.053265302 | -0.034763537 |
| sphingomyelin (d18:1/18:1, d18:2/18:0) | 100002106 | -0.095884519 | -0.066095056 |
| cis-4-decenoylcarnitine (C10:1) | 100002259 | 0.042693935 | 0.031625201 |
| 1-lignoceroyl-GPC (24:0) | 100002873 | 0.024304949 | 0.067117261 |
| 2-aminooctanoate | 100004227 | 0.072404293 | -0.017681508 |
| sphingomyelin (d18:1/24:1, d18:2/24:0)* | 100005986 | 0.06320928 | -0.101748225 |
| sphingomyelin (d18:1/20:2, d18:2/20:1, d16:1/22:2)* | 100006293 | -0.035787537 | 0.073090993 |
| behenoyl sphingomyelin (d18:1/22:0)* | 100006294 | 0.021411088 | 0.045802953 |
| sphingomyelin (d18:1/22:1, d18:2/22:0, d16:1/24:1)* | 100006295 | 0.070415571 | 0.074417262 |
| sphingomyelin (d18:1/22:2, d18:2/22:1, d16:1/24:2)* | 100006296 | -0.015261559 | -0.010093746 |
| lignoceroyl sphingomyelin (d18:1/24:0) | 100006298 | 0.149430985 | 0.104859313 |
| N-acetylkynurenine (2) | 100006378 | -0.022115455 | 0.042508263 |
| arabitol/xylitol | 100006430 | -0.025670805 | 0.022350977 |
| N-acetylglucosamine/N-acetylgalactosamine | 100006435 | -0.087355821 | -0.103447558 |
| sphingomyelin (d18:2/24:1, d18:1/24:2)* | 100008957 | -0.027731109 | -0.059135997 |
| 1-palmitoyl-2-palmitoleoyl-GPC (16:0/16:1)* | 100008984 | 0.009187221 | 0.080779936 |
| sphingomyelin (d18:0/18:0, d19:0/17:0)* | 100009027 | 0.01626401 | 0.025918873 |
| 1-palmitoyl-2-oleoyl-GPI (16:0/18:1)* | 100009066 | -0.121201498 | -0.066396164 |
| glycosyl ceramide (d18:2/24:1, d18:1/24:2)* | 100015745 | 0.02028594 | -0.065369235 |
| sphingomyelin (d18:2/24:2)* | 100015789 | -0.115852802 | 0.011620801 |
| sphingomyelin (d18:2/23:1)* | 100015791 | -0.134041602 | -0.118466286 |
| ethyl alpha-glucopyranoside | 100015965 | -0.012798479 | -0.064509494 |
| X-11315 | 999911315 | 0.048485827 | 0.007655075 |
| X-11372 | 999911372 | 0.01131222 | 0.059341654 |
| X-11478 | 999911478 | 0.06764464 | 0.055564077 |
| X-16935 | 999916935 | 0.058035061 | -0.082394453 |
| X-18913 | 999918913 | -0.042601229 | 0.108800876 |
| X-21315 | 999921315 | -0.073839292 | -0.086948688 |
| X-23644 | 999923644 | 0.059344836 | 0.075312526 |
| X-26062 | 999926062 | -0.068764526 | 0.081376396 |

### Supplementary Table 3. Correlations between peanut intake and Peanut-MetSig across subgroups in the discovery participants

| Subgroup | r | p |
| --- | --- | --- |
| Age<57 | 0.45 | 3.60E-40 |
| Age>=57 | 0.59 | 1.96E-92 |
| Gender(women) | 0.53 | 1.87E-65 |
| Gender(men) | 0.56 | 1.07E-72 |
| Race(Black) | 0.44 | 5.03E-28 |
| Race(White) | 0.43 | 9.50E-27 |
| Race(Chinese) | 0.47 | 1.90E-34 |
| EDU(high school or below) | 0.54 | 2.08E-102 |
| EDU(more than high school) | 0.54 | 6.57E-33 |
| Income(low) | 0.49 | 7.76E-50 |
| Income(middle to high) | 0.59 | 3.42E-86 |
| Smoking(never) | 0.55 | 2.78E-59 |
| Smoking(ever) | 0.51 | 2.27E-67 |
| Alcohol(no) | 0.54 | 4.36E-84 |
| Alcohol(yes) | 0.51 | 6.39E-45 |
| PA(low) | 0.55 | 1.35E-45 |
| PA(medium to high) | 0.55 | 8.43E-94 |
| Obesity(no) | 0.58 | 5.38E-57 |
| Obesity(yes) | 0.51 | 7.36E-77 |
| DM(no) | 0.56 | 3.42E-113 |
| DM(yes) | 0.51 | 9.79E-27 |
| HTN(no) | 0.54 | 2.87E-62 |
| HTN(yes) | 0.57 | 2.55E-79 |
| Dyslip(no) | 0.57 | 2.42E-105 |
| Dyslip(yes) | 0.47 | 3.70E-29 |
| **Total** | **0.55** | **8.18E-138** |
